# Breakthrough Discoveries for Thriving with Bipolar Disorder (BD^2^) Inaugural Cohort: Demographics and Pilot Iterative Learning to Drive Practice Improvement

**DOI:** 10.64898/2026.12.23.26371357

**Authors:** Mark A. Frye, Jennifer Kruse, Balwinder Singh, Fernando Goes, Kathryn E. Lewandoski, Kelly A. Ryan, Jair C. Soares, Samuel T. Savitz, Maria A. Stevens, Brittany Wolff, Jess G. Fiedorowicz, Lisa T. Eyler, Jorge Almeida, Caleb M. Adler, Caitlin Millet, Cara Altimus, Katherine E. Burdick

**Affiliations:** Department of Psychiatry & Psychology, Mayo Clinic, Rochester, Minnesota, USA; Department of Psychiatry and Biobehavioral Sciences, University of California Los Angeles, Los Angeles, California, USA; Department of Psychiatry and Behavioral Sciences, Johns Hopkins University School of Medicine, Baltimore, Maryland, USA; Department of Psychiatry, McLean Hospital, Harvard Medical School, Boston, Massachusetts, USA; Department of Psychiatry, University of Michigan, Ann Arbor, Michigan, USA; University of Texas Health Sciences Center at Houston, Houston, Texas, USA; Robert D. and Patricia E. Kern Center for the Science of Health Care Delivery, Mayo Clinic, Rochester, Minnesota, USA; University of Ottawa Institute of Mental Health Research at the Royal, Ottawa, ON, Canada; Department of Psychiatry, University of California San Diego, San Diego, California, USA; Department of Psychiatry and Behavioral Sciences, University of Texas at Austin, Austin, Texas, USA; Department of Psychiatry & Behavioral Neuroscience, University of Cincinnati College of Medicine, Cincinnati, Ohio, USA; Feinstein Institutes for Medical Research, Northwell Health, New York, New York, USA; Breakthrough Discoveries for thriving with Bipolar Disorder (BD²), Easton, MD, USA; Columbia University, New York State Psychiatric Institute, New York, New York, USA

**Keywords:** bipolar disorder, learning health system, longitudinal studies

## Abstract

**Background:** This investigation analyzed the Breakthrough Discoveries for Thriving with Bipolar Disorder (BD2) Integrated Network (IN-BD) inaugural data release and conducted an exploratory analysis of targeted pharmacotherapy utilization as a potential care gap to pilot iterative learning and build the foundation of a learning health network (LHN).

**Methods:** Written informed consent was obtained. Centralized raters confirmed bipolar I diagnosis and psychiatric comorbidities by structured interview. Symptoms of depression, mania, and psychosis were quantified by centralized ratings and patient reported outcomes. The Functional Assessment Short Test (FAST), World Health Organization – 5 Well-Being Index (WHO-5), and medication status were completed at the site level.

**Results:** The inaugural data included 615 bipolar I participants (mean age 41.2 yrs, 63% female). The mean BMI was 30 with 74.1% of the group classified as overweight or obese. While mean symptom severity was low, there was evidence of moderate functional impairment and poor wellbeing. Current/lifetime comorbidity patterns revealed high rates of alcohol (7.5%/49%) and cannabis (12.4/31.7%) use disorders. Mood stabilizers (51% atypical antipsychotic, 48% mood stabilizing anticonvulsant, 31% lithium) and antidepressants (39%) were commonly prescribed. Amongst all sites, there were differences in utilization of lithium, levothyroxine, metformin, and naltrexone.

**Conclusions:** Despite minimal mood symptoms, this inaugural bipolar data set identifies moderate functional impairment and poor wellbeing in the context of high rates of obesity and substance use. Site specific differences in targeted pharmacotherapies reveal potential examples of variation that can be leveraged to generate new knowledge in hopes of ultimately improving outcomes in bipolar disorder.

## Introduction

Bipolar disorder (BD) is a chronic disease that is associated with substantial illness burden that impedes living healthy, productive, and meaningful lives with agency and autonomy (Morton et al., 2022; Singh et al., 2025). Individuals with BD have a <u>decreased</u> <u>lifespan gap</u> by more than a decade (Chan et al., 2022); while death by suicide is recognized as illness specific, the main driver of premature mortality is from natural causes such as cardiovascular disease, diabetes, and respiratory illness (Biazus et al., 2023). There is a second <u>increased healthspan – lifespan gap</u> representing years lived with disease or disability (Garmany & Terzic, 2024). The WHO Global Health Observatory identified the US as having the highest, nearly 13 years, healthspan-lifespan gap, driven in large part from mental health and substance use disorders. Similarly, in a defined US population, anxiety/depression/bipolar disorder had the third highest health care utilization, behind joint disorders and dermatological conditions, with a notable increase in healthcare visits for individuals with lower education from disadvantaged communities (Salmons et al., 2025). These data underscore the critical need for person-centered therapeutic interventions targeting mood stabilization, sobriety / abstinence, and cardiometabolic burden that can be scalable in current integrated care models. This is the current landscape that has been a driving force for developing the Integrated Network of Breakthrough Discoveries for Thriving with Bipolar Disorder (BD^2^), a longitudinal research cohort study embedded in a learning health network (LHN) (Altimus et al., 2023).

As defined by the Agency for Healthcare Research and Quality (AHRQ), a learning health system is a “health system in which internal data and experience are systematically integrated with external evidence, and that knowledge is put into practice” (Easterling et al., 2022). Key characteristics of a LHS include stakeholder engagement and support for research and quality improvement activities, data infrastructure, measurement-based care, and processes for translating research findings into care delivery improvement. A Learning Health Network (LHN) applies the LHS model to a network of organizations. Key activity of an LHN is comparing performance across sites to identify clinical variation that can generate knowledge about what factors are driving the deviation and how those factors may be used to develop change ideas to scale the best practices across the network (Lipschitz et al., 2026; Savitz et al., 2025).

To introduce the BD^2^ IN-BD, baseline data from the inaugural 615 participants with BD are presented. Further, to illustrate the potential of these data to inform the work of the LHN, an exploratory analysis of key targeted pharmacotherapy utilization patterns, long recognized as care gaps in bipolar disorder, was conducted to build the foundation of a measurement-based care-oriented learning health network (LHN) (Savitz et al., 2025). The BD^2^ Integrated Network (IN-BD) prioritized 1) lithium underutilization in US (Singh et al., 2024) despite its recognition as a gold standard mood stabilizer with observational studies identifying reduction in suicidality (Wang et al., 2025), 2) metformin (Calkin et al., 2022) as a treatment for bipolar depression with insulin resistance, 3) GLP-1 agonists for cardiometabolic burden in bipolar disorder (McElroy et al., 2024) and 4) FDA approved drugs for alcohol use disorder given high a prevalence rate in bipolar disorder with low utilization of these treatments (Kilbourne et al., 2006; Yocum et al., 2027)

## Methods

We present a cross-sectional analysis of the BD^2^ longitudinal cohort study, the protocol of which has been published (Baxi et al., 2025). Each participant provided written informed consent through a centralized IRB Biomedical Research Alliance of New York (BRANY) LLC, Protocol # BD2IN-LCP-100 approved 11/3/2023. Inclusion criteria included: participants aged 18-85 with a diagnosis of bipolar I disorder as per the Structured Clinical Interview for DSM-5 Disorders Research Version (SCID-5-RV), ability to provide written informed consent, ability to understand and speak English, and mood and related symptoms stable enough to participate in the protocol based upon clinician’s or site investigator’s judgement. The exclusion criteria included an inability to provide written informed consent, known neurodegenerative and dementing conditions, and any unstable medical disorder that, at the discretion of the site investigator, would interfere with participation. Additional psychiatric and medical comorbidity was not an exclusion.

The six inaugural clinical sites of the Integrated Network included Johns Hopkins University, Mass General Brigham-McLean Hospital, Mayo Clinic, University of Michigan, UTHealth Houston, and University of California, Los Angeles. A second wave of sites joined the Network in 2025; however, their participants are not included in the inaugural data release and are not presented in this manuscript. These sites included: the Feinstein Institutes for Medical Research, Ottawa Hospital Research Institute, University of California, San Diego, University of Cincinnati - Lindner Center of Hope, and the University of Texas at Austin. First subject enrolled March 1, 2024, with ongoing enrollment targeting following 4000 individuals for 5 years.

The Feinstein Institutes for Medical Research served as the Network’s Clinical Coordinating Center (CCC) conducting centralized diagnostic interviews and symptom severity ratings including the Montgomery-Åsberg Depression Rating Scale (MADRS) (Montgomery & Asberg, 1979), Clinician-rated Quick Inventory for Depressive Symptoms (QIDS-C) (Rush et al., 2000), Young Mania Rating Scale (YMRS) (Young et al., 1978), Clinical Global Impression for Bipolar Disorder (CGI-BP) (CGI-BP; Spearing et al., 1997), and the Brief Psychotic Rating Scale (BPRS) (Overall & Gorham, 1962). Additional research questionnaires, including the Functional Assessment Short Test (FAST) (Rosa et al., 2007) and World Health Organization-5 Well-Being Index (WHO-5) (World Health Organization), and medication status were completed at the site level. Patient reported outcomes included the Patient Health Questionnaire 9 (PHQ-9) (Kroenke et al., 2001) for depression and the Patient Mania Questionnaire (PMQ-9) (Cerimele et al., 2022). Indoc Systems served as the Integrated Network’s Data Coordinating Center (DCC), responsible for data aggregation, curation, harmonization, and sharing with sites. Mayo Clinic Laboratories facilitated biospecimen collection and processing procedures, performed research laboratory testing, and provided long-term biorepository storage. Medication status within the BD² Integrated Network was captured via clinician-completed concomitant medication (CNMD) forms and reconciled against the Structured Clinical Interview for DSM-5 (SCID) to ensure accuracy. All clinical, medication, and laboratory data are standardized at each site and then submitted to the DCC, which processes and validates the data before making it available to network participants.

### Statistical Analysis

Descriptive analyses were conducted on baseline characteristics, encompassing demographics, patient-reported outcomes, and research questionnaires. Continuous variables were summarized as means with standard deviations (± SD) and categorical variables were reported as frequencies and percentages. In the exploratory analysis, associations between pharmacotherapy utilization status (prescribed vs not prescribed) were compared across study sites and analyzed using Pearson’s chi-square tests for all medications other than naltrexone. The Fisher–Freeman–Halton exact test was used for naltrexone, which had expected cell counts of <5. Cell sizes with fewer than 5 individuals were suppressed to preserve participant privacy. All analyses were conducted using Stata 17 (StataCorp, 2021). P-values < 0.05 were considered statistically significant in this exploratory analysis.

## RESULTS

### Demographics

The demographics of the cohort (n=615) are presented in Table 1. The mean age was 41 years, and most participants (62.9%) were female, white non-Hispanic (72.8%), with at least a 4-year college degree (59.7%). More than 60% were never married, separated, or divorced and nearly 60% were fully or partially employed.

**Table 1.**
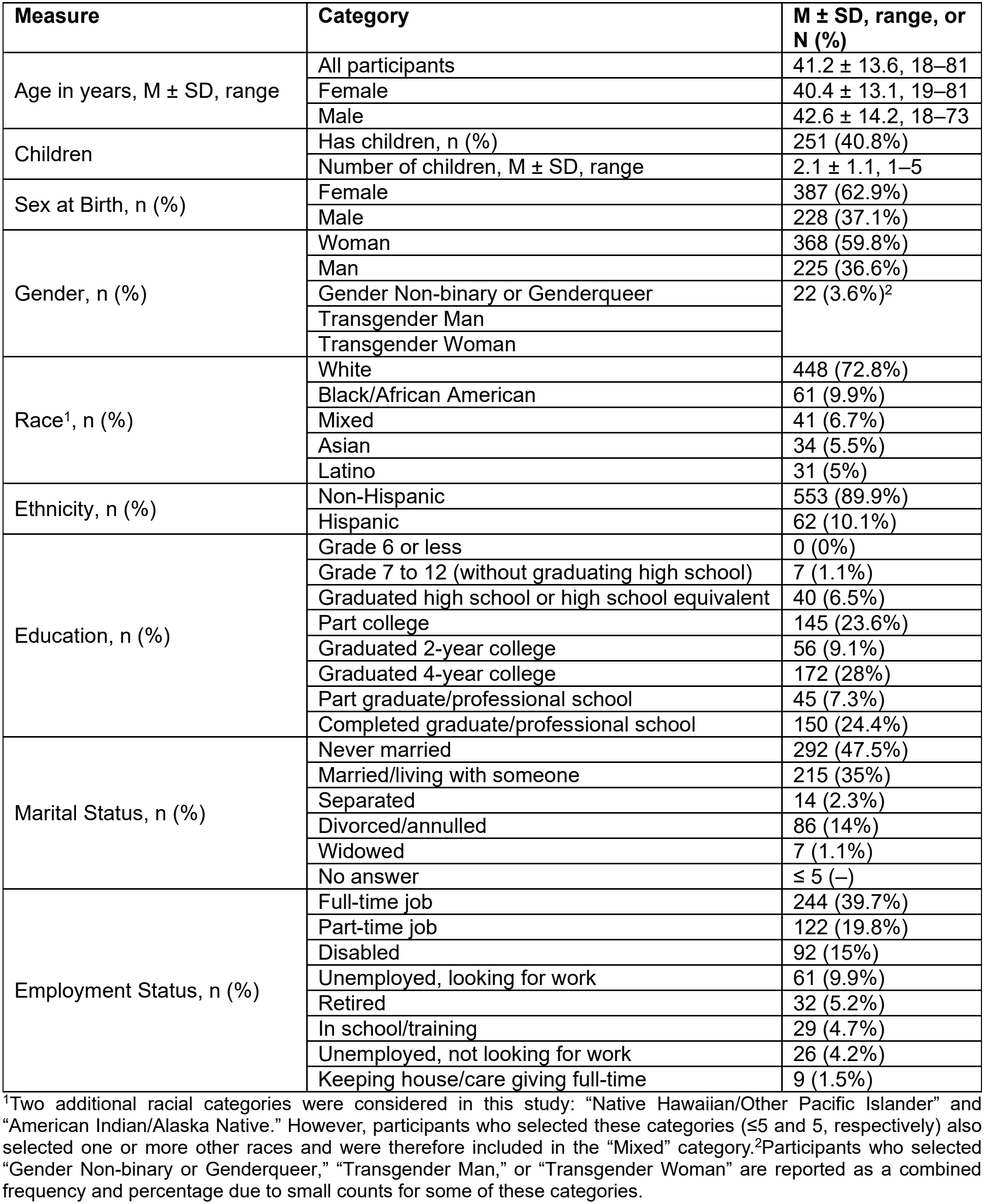
Participant Demographics for Inaugural Data (N=615)

### Age at Onset and Hospitalization History

As presented in Table 2, the SCID-5-RV data identified mean first depressive episode at age 16.5 years, mean first manic episode at age 16.8 years, and mean first psychotic symptoms at age 22. Past hospitalization history was captured in two ways. First, total number of prior hospital visits reflected an average frequency of hospitalization over the course of illness (3.7 ± 6.4) with nearly equivalent admissions for both depression and mania (1.9). Second, an annual rate of hospitalization was calculated as number of hospitalizations / total duration of illness in years (0.2 ± 0.3 hospitalizations per year).

**Table 2:** Age-at-onset and past hospitalizations by SCID.

| **Event** | **Mean ± SD, Range (N)** |
|---|---|
| First psychotic symptoms, Age at Onset | 22.1 ± 9.1, 5–60 (613) |
| First Depressive Episode, Age at Onset | 16.4 ± 7.6, 3–56 (615) |
| First Manic Episode, Age at Onset | 16.8 ± 8.1, 3–56 (592) |
| Total number of hospitalizations, Count | 3.7 ± 6.4, 0–100 (615) |
| Hospitalization rate<sup>1</sup> | 0.20 ± 0.32, 0.00–3.33 (614) |
| Hospitalizations for depression, Count | 1.7 ± 3.7, 0–29 (614) |
| Hospitalizations for mania, Count | 1.9 ± 3.4, 0–39 (614) |

<sup>1</sup> Hospitalization rate (per year) = number of hospital visits (depressed + manic) / duration of illness in years; reflects the average frequency of hospitalizations over the course of bipolar disorder.

### BMI, Symptom Burden, and Psychiatric Comorbid Conditions

The mean BMI was 30.0 ± 7.20; WHO BMI classification percentages included normal weight or underweight (25.9%), overweight (32.5%), obesity class 1 (20.4%), obesity class 2 (12.1%), and obesity class 3 (9.1%). There was a relatively broad range of symptom severity (Table 3). While the mean symptom severity revealed only mild depression (MADRS 7.16 ± 7.66, QIDS 4.39 ± 3.89, CGI-severity depression 2.27 ± 1.36, PHQ-9 = 7.19 ± 6.18), minimal hypomania (YMRS 2.47 ± 3.70, CGI-severity mania 1.28 ±0.7, PMQ 5.88 ± 5.44), and clinically insignificant symptom domains of psychosis (BPRS 23.89 +/- 5.26), there was evidence of moderate functional impairment (FAST 23.6 +/- 15.58) and poor wellbeing (WHO-5 13.10 ± 5.84). Current / lifetime comorbidity patterns are presented in Table 4. The highest comorbidity patterns included alcohol (7.5%/49.1%) and cannabis (12.4%/31.7%) use disorders, generalized (18.9%/28.5%) and social anxiety (10.2%/15.9%) disorders, post-traumatic stress disorder (11.5%/37.1%), and attention-deficit/hyperactivity disorder (current 13.2%).

**Table 3:** Centralized and Patient Reported Current Symptom Profile.

| **Rating Scale** | **Summary Statistics,** M+/-SD, range (n) |
|---|---|
| MADRS | 7.2 ± 7.7, 0–36 (615) |
| QIDS, M ± SD, range (n) | 4.4 ± 3.9, 0–22 (615) |
| PHQ-9 | 7.2 ± 6.2 |
| YMRS | 2.5 ± 3.7, 0–25 (615) |
| PMQ9 | 5.9 ± 5.4 |
| CGI-BP | 2.3 ± 1.4, 1–6 (615) |
| Depression | 2.3 ± 1.4, 1–6 (615) |
| Mania | 1.3 ± 0.7, 1–5 (615) |
| Overall BPRS score | 23.9 ± 5.3, 18–52 (608) |
| WHO-5 | 13.1 ± 5.8, 1-25 (601) |
| Overall FAST score | 23.6 ± 15.6, 0–68 (598) |
| Autonomy | 3.1 ± 3.0, 0–12 (603) |
| Occupational | 5.4 ± 4.9, 0–15 (601) |
| Cognitive | 5.4 ± 3.6, 0–15 (602) |
| Financial | 2.3 ± 2.0, 0–6 (603) |
| Interpersonal | 5.3 ± 4.4, 0–18 (601) |
| Leisure | 2.1 ± 1.8, 0–6 (603) |

QIDS = Quick Inventory of Depressive Symptomatology–clinician rated. QIDS Atypical = sum of Hypersomnia, Appetite Increased, Weight Increased, and Psychomotor Slowing items (range 0–12). Individual item scores range from 0–3. BPRS Psychotic subscale = conceptual disorganization, grandiosity, suspiciousness, hallucinatory behavior, unusual thought content, disorientation. Affective subscale = somatic concern, anxiety, guilt, tension, depressive mood. Negative subscale = emotional withdrawal, blunted affect. Behavioral/Motor subscale = mannerisms/posturing, hostility, motor retardation, uncooperativeness, excitement.

**Figure 1.**
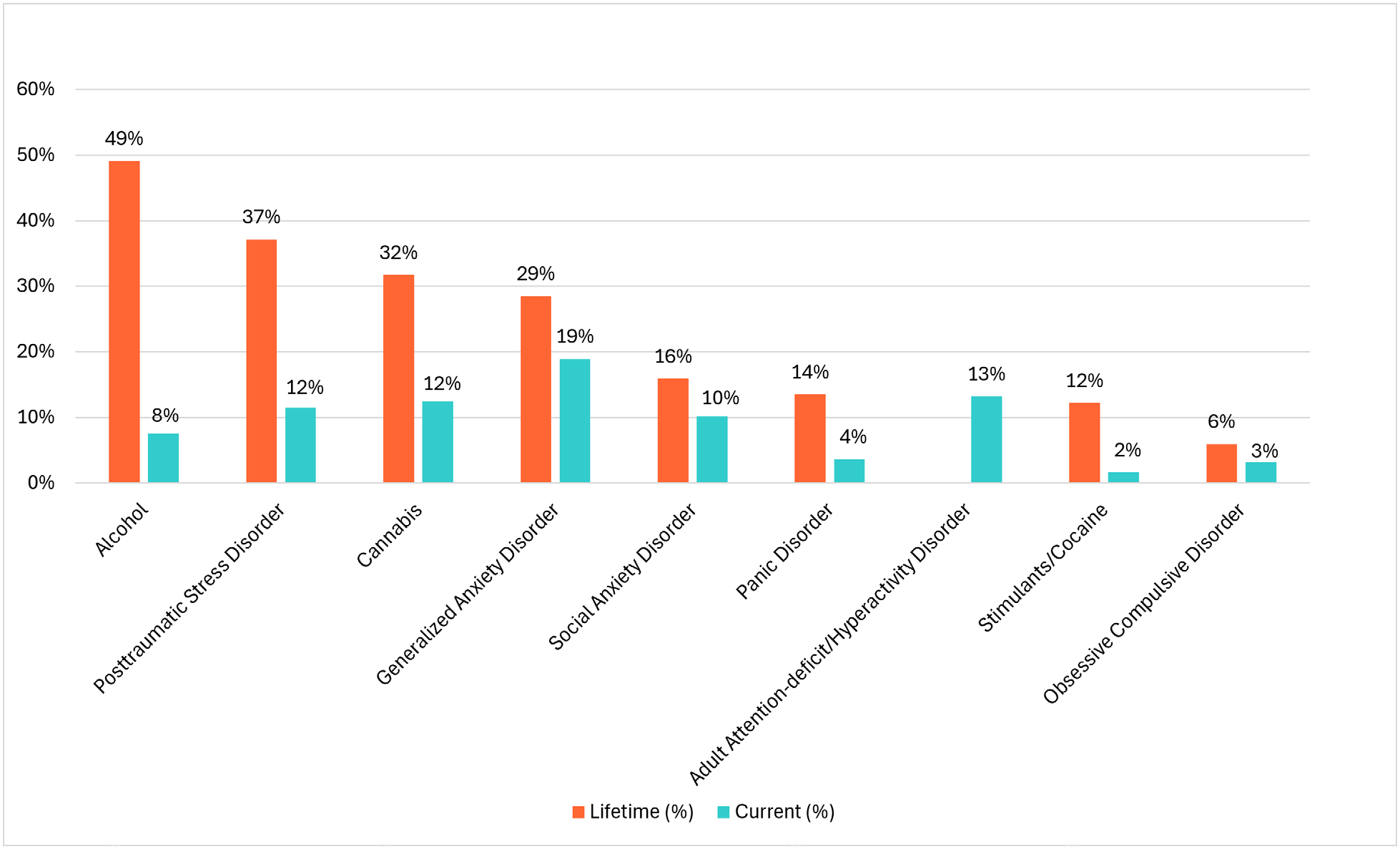
Psychiatric Comorbidities.

### Medications

The mean number of currently prescribed psychotropic medications was 2.5. The participant medication exposure included nearly 51.4% (n=316) on an atypical antipsychotic (n=135 quetiapine, n=95 aripiprazole, n=56 lurasidone, n=61 olanzapine), 48% (n=295) on a mood stabilizing anticonvulsant, (n=247 lamotrigine, n=58 divalproex), 38.7% (n=238) on an antidepressant [n=120 bupropion, n=86 trazodone, n=40 sertraline, n= 37 escitalopram, antidepressant monotherapy (3.3%)], 31.2% (n=192) on lithium, and 14.3% (n=88) on a thyroid supplement (levothyroxine). Of the 615 participants with an obesity BMI (42%), antipsychotics at greatest risk for weight gain (quetiapine, olanzapine, clozapine) were utilized 42% of the time. Despite a prevalence rate of overweight / obesity of more than 74%, only 13.9% and 13% were prescribed metformin or a GLP-1 agonist, respectively. Despite nearly 50% with a history of alcohol use disorder, only 4.7% of participants were prescribed naltrexone.

### Exploratory Analysis

As shown in Figure 2, there were significant site differences (<0.001) in use of lithium ranging from 18.1% - 52.3%, as well as levothyroxine (<0.05) with range from fewer than 5 participants to 20.2% at site 5. Similarly, while metformin and GLP-1 receptor agonists were prescribed in 13.9% and 13.0%, respectively, of participants with a BMI meeting classification for overweight or obesity, there were significant site differences (<0.05) for metformin only with range from fewer than 5 participants to 22.3%. Finally, only 14 participants (4.7%) with a lifetime alcohol use disorder were prescribed naltrexone, with no significant site variation; the largest use was at one site (6 of 80, 7.5%), with fewer than 5 at each of the five other sites.

**Figure 2.**
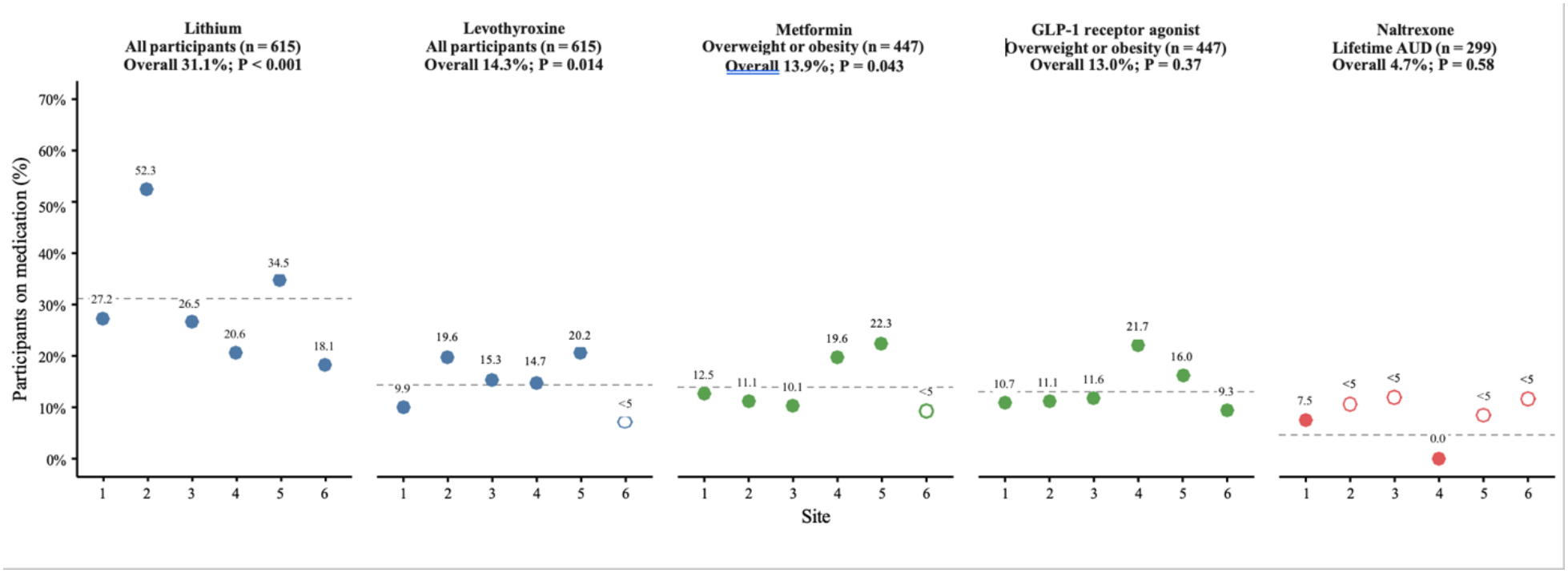
Site variation in key targeted pharmacotherapies. ^a^ P values from χ² tests comparing medication use across the six sites; the Fisher–Freeman–Halton exact test was used for naltrexone, where expected cell counts were <5. Counts 1-4 are suppressed, displayed as <5, and plotted at the upper bound (5/ site n) using an open circle. Dashed line represents overall use. ^b^ Overweight or obesity defined as BMI ≥25 kg/m² per World Health Organization criteria (overweight, 25.0–29.9 kg/m²; obesity, ≥30.0 kg/m²); categories were combined because of small cell counts when separated. ^c^ Lifetime AUD defined as any prior diagnosis of AUD, including participants with current AUD. ^d^ Use of AUD medication was low at every site: no participant with lifetime AUD had used acamprosate, and fewer than 5 had used disulfiram. **Abbreviations:** AUD, alcohol use disorder; BMI, body mass index; GLP-1, glucagon-like peptide-1.

## DISCUSSION

These inaugural data from the BD^2^ Integrated Network represent the first 615 participants with BDI at time of baseline visit into the study. The overall goal is to follow 4,000 participants for five years with annual visits to complete MRI scanning, research laboratory work, and cognitive testing; in the interval, participants will be followed digitally, tracking patient reported outcomes. Thus, this small sample, single, cross-sectional analysis is a first look at what will be an emerging multimodal longitudinal cohort that will be positioned to identify illness trajectories and correlates to thriving with bipolar disorder (Baxi et al., 2025).

These initial data identify a broad range of symptom severity. While mean symptom severity was low with mild depression, minimal mania, and clinically insignificant psychosis, there was evidence of moderate functional impairment and poor wellbeing as measured by the FAST and WHO-5 respectively. These results underscore that achieving relative affective stability does not equate to optimal outcomes, especially in the domains of everyday functioning and overall wellbeing. Systematic reviews underscore the utility of functional assessment, both global and domain specific (Chen et al., 2019) and further identify functional impairment after both episodes of mania (Tohen et al., 2003) and bipolar depression (Frye et al., 2006).

Pharmacotherapy patterns for this BD^2^ Integrated Network cohort resemble other cohort studies, such as the Global Bipolar Consortium (GBC), with high utilization of atypical antipsychotics and to a lesser degree mood stabilizing anticonvulsants and lithium (Singh et al., 2024). The extensive use of antidepressants in BD, despite limited evidence base, confirms earlier observations (Rhee et al., 2020) and may underscore, in these inaugural data, both depressive predominant polarity of the illness and comorbidity with anxiety disorders and PTSD where there is an evidence base for antidepressant pharmacotherapy. The International Society for Bipolar Disorders (ISBD) Task Force recommendation, to ensure antimanic mood stabilization when pursuing antidepressant treatment in individuals with bipolar I disorder, (Pacchiarotti et al., 2013; Yatham et al., 2018) was followed in most cases. There is additional recognition that decision support tools could be valuable for managing bipolar depression in primary care (Fuentes-Salgado et al., 2025; Park et al., 2025).

These data align with the established literature that most patients with BD struggle with weight. Certain depressive symptoms (i.e., hypersomnia, carbohydrate craving, leaden paralysis) and pharmacotherapy (i.e., weight liable antidepressants, mood stabilizers, atypical antipsychotics) significantly contribute to weight gain (McIntyre et al., 2024). Treatment that reduces both obesity, morbidity and depression would positively impact individual patients and may help shape public policy.

These data also confirm high rates of substance use disorders and high rates of obesity. Comorbidity with alcohol use disorders increases the illness course severity and reduces subsequent treatment response. Pharmacological treatments for alcohol use disorders, when present, were underutilized with naltrexone use reported in roughly 5% of those with alcohol use disorders, comparable to slightly less than the 9% reported from the All of US cohort (Le et al., 2024). Our data are limited as we do not know the length of time of naltrexone maintenance as a function of length of sobriety; it is possible that naltrexone was used successfully for a remote alcohol use disorder and was considered no longer clinically necessary. Nonetheless, this highlights a need for integrated care to address concurrent substance use disorders (Salloum & Brown, 2017).

This investigation, recognizing high rates of obesity and substance use, as well as site variation in key targeted pharmacotherapies begins to illustrate the concept of learning health or iterative learning. Our BD^2^ community, based on these data has prioritized several gap areas for change ideas or quality improvement. These include optimizing lithium mood stabilization as well as better targeted comorbidity interventions focused on patient-centered treatment of obesity and screening for addiction.

Lithium is the first in class, historical gold standard mood stabilizer that is underutilized, particularly in the US (Rhee et al., 2020; Singh et al., 2025) despite observational and national registry studies reporting reduction in suicidality (Wang et al., 2025) and lower rates of cardiovascular and cerebrovascular disease (Ponzer et al., 2023) respectively. In this BD^2^ analysis, overall use of lithium and levothyroxine differed significantly across sites. Further BD^2^ work will proceed to better understand site-level variation that may inform potential best practices focused on optimizing lithium for mood stabilization with mitigation for any lithium associated change in thyroid economy. Long-term lithium associated thyroid dysfunction is well known with recent cohort estimation up to one-third of lithium treated bipolar individuals (Joseph et al., 2023). A gender risk differential is clear with women have a greater risk of lithium-associated thyroid abnormality (Özerdem et al., 2014). There is further evidence to suggest lithium associated thyroid change is associated with increased depression severity (both duration and symptom burden) and rates of rapid cycling with greater likelihood for intervention for bipolar depression (Frye et al., 2009).

Notably, 42% of BD^2^ participants have struggled with obesity and 42% are on antipsychotics with elevated risk of weight gain. Furthermore, there was significant variation in the use of metformin amongst the six sites. We are currently developing educational tools (e.g., grand rounds) for clinicians that focus on heart and brain health optimizing evidence-based practices, collaborative conversations, and motivational interviewing. Quality improvement projects, with a shared decision-making focus, will target participant centered evidence-based treatment interventions, that could be feasibly integrated both in primary and specialty care. Previous initiatives such as COMPASS, a national collaborative approach to care which provided care managers to patients with major depression and diabetes and or cardiovascular disease may prove to be a good initial road map for better brain and heart health in bipolar disorder (Coleman, Hemmila, et al., 2017; Coleman, Magnan, et al., 2017).

Similarly, alcohol use disorder is prevalent, yet FDA-approved pharmacotherapies remain underutilized overall, with naltrexone prescriptions occurring primarily at one site with minimal utilization across other sites. Again, our data does not account for time of naltrexone maintenance as a function of length of sobriety. Building on the focus on screening and brief interventions for addiction in BD, a second educational forum (e.g., grand rounds) curriculum on substance use is rolling out across the network to support evidence-based practice for co-occurring substance use disorders. Existing frameworks that could serve as a roadmap include Screening, Brief Intervention, and Referral to Treatment (SBIRT) (Barbosa et al., 2026; Kamath et al., 2022).

Beyond practice variation (Savitz et al., 2025), such inter-site differences may be significantly related to several underlying factors, including patient case-mix, care delivery models, and health care organization. In addition, regional variations in health care financing, operational workflows, and differences in access to care inherently shape the delivery of both psychiatric and medical care. In this preliminary analysis, these site comparisons were unadjusted, so we could not separate these factors from differences in patient and practice characteristics.

Differences were also medication-specific: use of lithium, levothyroxine, and metformin significantly varied across sites, whereas use of GLP-1 receptor agonists and naltrexone did not, and use of AUD medication was low across sites, which may point to a care gap shared across the network. Ultimately, the purpose of this analysis was not to definitively isolate these underlying factors, but rather to demonstrate how an integrated learning health network can leverage site deviance and shared gaps as a signal with the longer-term goal of driving delivery initiatives that optimize care in people living with BD-I.

In summary, the BD^2^ Integrated Network represents a potential advance in how research and quality improvement work is done to improve outcomes for people with bipolar disorder. BD^2^ leverages the ability of LHNs to identify and rapidly disseminate best practices and combines it with the rich data available from a longitudinal cohort study, as well as new research findings from the Discovery Research teams. In the coming years, we expect BD^2^ to fulfill its promise to improve care delivery and ensure that all people with bipolar disorder thrive.

## Data Availability

Data used in the preparation of this article were obtained from the BD2 Integrated Network study (Dataset Version: 1.2) sponsored by Breakthrough Discoveries for thriving with Bipolar Disorder (BD2; https://ror.org/00z5dw933). To access the data, researchers must register for the BD2 Data Platform at https://bd2datarelease.indocpilot.io/.

